# Associations between community-led musculoskeletal treatment and earnings, employment and benefit receipt: a national linked data study in England

**DOI:** 10.64898/2026.12.17.26370736

**Authors:** Christina Nascimento, Hannah Aston, Vahé Nafilyan, Emma Sharland, Daniel Ayoubkhani

**Author notes:** **Corresponding author:** Hannah Aston. These authors are joint first authors and contributed equally to this work (Christina Nascimento, Hannah Aston).

## Abstract

Musculoskeletal conditions lead to poorer employment-related outcomes, but evidence on treatment effects remains scarce. We linked administrative data to examine earnings, employment, and benefits among working-age adults receiving community-led Physiotherapy or Musculoskeletal Services in England. We used an interrupted time series design to compare labour market trajectories with a counterfactual scenario. After five years, monthly earnings were £668 and £465 higher for Physiotherapy Services and Musculoskeletal Services, employment was 8.2 and 4.4 percentage points higher, and benefits receipt was 7.4 and 17.1 percentage points lower, respectively. Community-led MSK treatments are therefore associated with favourable economic outcomes.

## Introduction

Musculoskeletal (MSK) conditions are a leading cause of disability (1), affecting approximately one-third of the UK population. They account for up to 30% of general practice consultations in England (2) and approximately £5 billion in annual healthcare costs (3). MSK conditions are also associated with lower earnings and employment, higher benefit receipt and increased sickness absence (4).

Few studies have used linked, population-level administrative data to examine labour market outcomes following community-led MSK treatments (5). We addressed this evidence gap by linking community healthcare records with administrative labour market data to examine trajectories in earnings, paid employment, and benefit receipt among working-age adults receiving treatment through community-led physiotherapy or MSK services in England.

## Methods

### Study design and data sources

We conducted an observational, retrospective longitudinal study using the NHS Community Services Data Set (CSDS) to identify individuals with a primary referral reason of MSK, who received community-led treatment through Physiotherapy Services or MSK Services. The latter can include physiotherapy, occupational therapy, exercise and rehabilitation, pain management, and self-management support. CSDS records were linked at person level to the 2011 Census for England and Wales, Office for National Statistics (ONS) death registrations, HM Revenue and Customs (HMRC) Pay As You Earn (PAYE) Real Time Information (RTI), and Department for Work and Pensions (DWP) benefits data. Supplementary Table 1 describes the data sources and their use; Supplementary Figure 1 shows the study population flow diagram.

Eligible individuals were enumerated in the 2011 Census as usual residents of England, successfully linked to NHS and HMRC records, and aged 25 to 64 years at first treatment. They had an elective (non-emergency) referral to either MSK Services or Physiotherapy Services between 1 April 2017 and 30 November 2022 (the latest available CSDS records), and a first attended appointment within two years of referral, with longer waits considered likely data errors. The cohorts were analysed separately, with one record per individual per service based on the earliest referral date within each service. Individuals treated by both services could enter both cohorts.

### Study period and follow-up

The treatment period, defined as the interval between the first and last attended appointments, was excluded from the analysed data, with the month of the last appointment (i.e. end of treatment) designated Month 0. Individuals were followed for 12 months before treatment and up to 60 months after treatment, subject to PAYE data availability (1 April 2014 to 31 March 2025), censoring for death and age restrictions. Monthly observations were restricted to when individuals were aged 30 to 59 years to ensure that all age groups present at the last appointment could contribute to age-standardised estimates throughout follow-up before ageing out of the eligible range.

### Exposure

The exposure was receipt of community-led treatment for an MSK condition through either Physiotherapy Services or MSK Services, as recorded in CSDS.

### Outcomes

Outcomes were gross monthly employee pay (including zero for those not earning), paid employee status, and receipt of any benefit. Pay was top-coded at the 99.9th percentile and expressed in 2025 prices using the Consumer Price Index including owner occupiers’ housing costs (CPIH). Paid employee status was defined as gross monthly pay exceeding £0. As PAYE data cover employees only, individuals who were self-employed appear in the data as receiving £0 pay and were classified as not paid employees in this analysis. The benefit outcome was receipt of any qualifying benefit, as defined in Supplementary Table 2, identified using DWP records.

### Statistical analysis

We adapted an interrupted time-series design described previously (6). In brief, age-standardised monthly mean earnings, the likelihood of being in paid employment and likelihood of benefit receipt and earnings amongst the employed were estimated before and after treatment for each service type. To derive estimates of treatment effects, linear regression models were fitted to age-standardised values of earnings, employment and benefit receipt for 12 months before attending treatment. Counterfactual trajectories representing expected outcomes in the absence of treatment were projected from pre-treatment trends, with segmented regression used to identify the break point interpreted as the point at which health began to decline before treatment. Treatment effects were calculated as the difference between observed and modelled outcomes over the 60-month post-treatment follow-up period. 95% confidence intervals (CIs) were generated via simulation.

### Sensitivity analyses

We used second- and third-order polynomial models to allow gradual, non-linear changes across the full pre-treatment year. We also excluded individuals with a Hospital Episode Statistics (HES) Admitted Patient Care (APC) record within the Trauma and Orthopaedics specialty prior to or during the study period, to minimise the potential influence of secondary care. We also ran our analysis for earnings amongst the employed population to better understand the mechanisms driving our results, and stratified the analysis by sex.

### Statistical software

Linkage and data preparation used Spark 2.4.0; analyses used R 3.5.1.

## Results

### Characteristics

Between 1 April 2017 and 30 November 2022, 62,910 study-eligible individuals in England received treatment through Physiotherapy Services and 119,618 through MSK Services. The mean age of individuals receiving treatment was 46.8 years (SD 8.0) in Physiotherapy Services and 46.7 years (SD 8.0) in MSK Services. Females accounted for 61.8% and 61.4% of the respective cohorts. The majority of individuals were White British (87.3% and 81.6%, respectively). More detailed demographic characteristics of the study population are presented in Supplementary Table 3.

### Estimated treatment effects on earnings, employment and benefit receipt

For both cohorts, age-standardised earnings increased following the end of treatment after a pre-treatment decline, while the decline in employment stabilised and the prevalence of benefit receipt continued to increase, albeit more slowly than before treatment. Differences between observed and counterfactual trajectories based on pre-treatment trends were evident within the first 12 months post-treatment and generally increased over time.

At 60 months, differences from counterfactual trajectories were generally larger for employment in Physiotherapy Services and benefit receipt in MSK Services (Figure 1). For individuals receiving Physiotherapy Services, monthly earnings were £668 higher (95% CI: £642 to £693) than expected by the counterfactual trajectory, the likelihood of employment 8.2 percentage points higher (95% CI: 7.6 to 8.7), and the likelihood of benefit receipt 7.4 percentage points lower (95% CI: -7.8 to -6.9). Corresponding estimates for MSK Services were £465 (95% CI: £443 to £489), 4.4 percentage points (95% CI: 3.9 to 4.9), and 17.1 percentage points (95% CI: -17.5 to -16.8), respectively.

**Figure 1.**
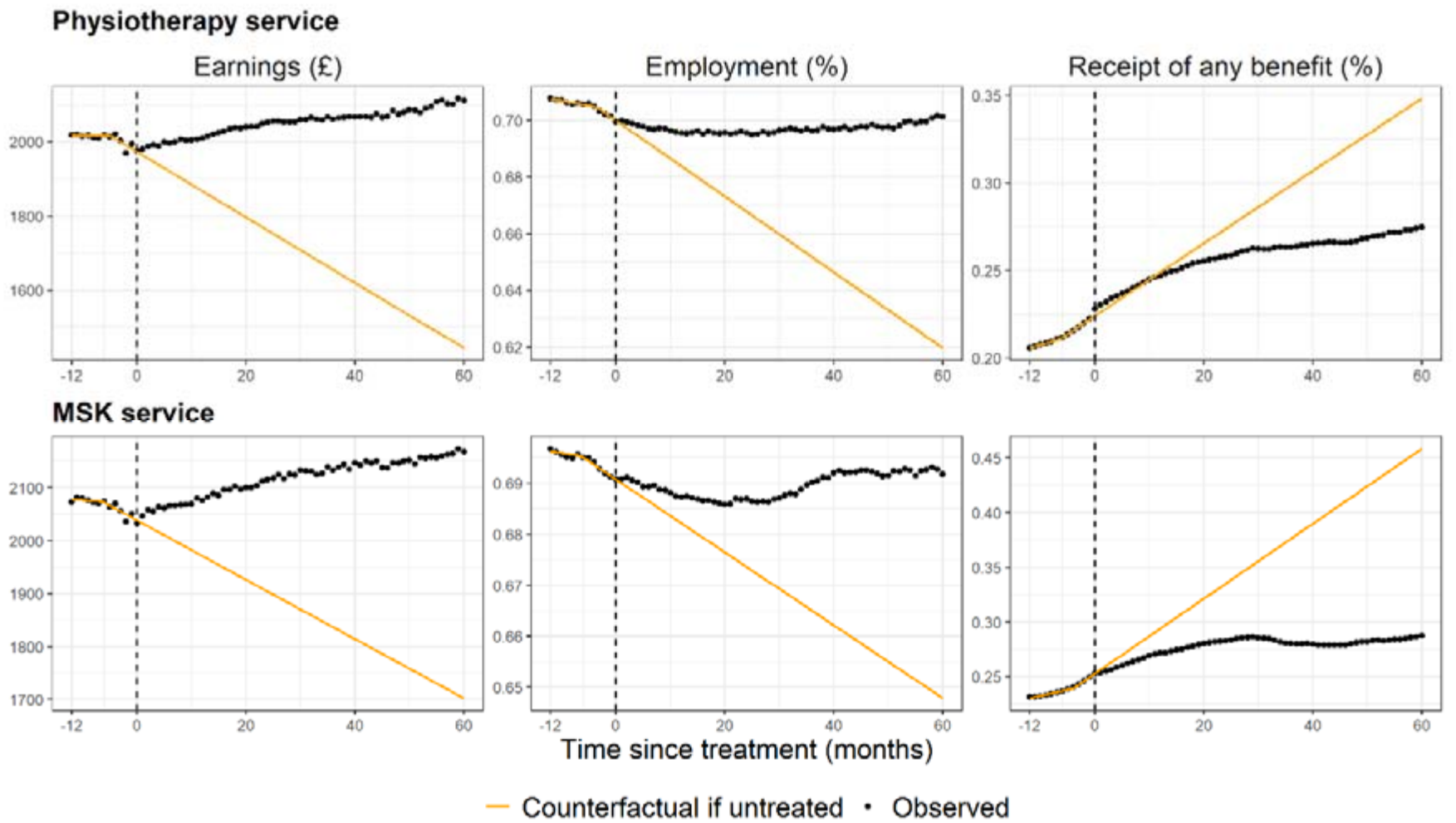
Age-standardised trajectories for Physiotherapy and MSK services across earnings (£), employment rate (%), and receipt of any benefit (%).

### Sensitivity analyses

Restricting the analysis to individuals without a hospital admission within the Trauma and Orthopaedics specialty before or during the study period produced broadly similar findings across all three outcomes. The largest differences were observed for higher earnings in the Physiotherapy Services cohort and lower benefit receipt in the MSK Services cohort. Earnings among employees and stratifying by sex followed similar trends (see Supplementary materials for full results).

## Discussion

Following community-led MSK or physiotherapy treatment, earnings and employment were higher, and benefit receipt lower than expected from pre-treatment trends. Findings were broadly similar after excluding individuals with Trauma and Orthopaedics admissions, suggesting that these admissions did not explain the observed associations. Our findings are consistent with previous evidence suggesting that MSK treatment may support work participation and reduce disability (7).

Pre-treatment deterioration suggests that individuals may access MSK or physiotherapy treatment when their condition is already affecting their capacity to work. Subsequent divergence from counterfactual trajectories may reflect an improved ability to remain in or return to employment, potentially through reduced pain or improved physical functioning. Higher average earnings may reflect both greater employment and higher earnings among those employed, possibly because of increased working hours or hourly pay. However, clinical outcomes and mechanisms were not measured directly, and differences between services should not be interpreted as evidence of comparative clinical effectiveness, as they may reflect differences in treatments, individual characteristics, condition severity, referral pathways or recording practices.

### Strengths and limitations

To our knowledge, this study provides novel population-level evidence by quantifying the associations between community-led MSK and physiotherapy treatment and earnings, employment and benefit receipt using administrative data linked to community healthcare records.

The use of routinely collected data reduces recall and reporting bias, while the longitudinal design enabled trajectories to be assessed over up to five years. The study also reflects real-world NHS service delivery, enhancing its policy relevance.

However, the observational design precludes causal inference. Counterfactual projections from pre-treatment trends may not capture how outcomes would have evolved without treatment. PAYE excludes self-employment, which represents approximately 13.0% of UK employment (8), potentially misclassifying employment status and introducing measurement error in earnings. Residual confounding by individual characteristics, disease severity and referral pathways may also influence the observed associations. CSDS completeness and accuracy depend on provider recording and submissions and may vary between providers and over time. Some individuals receiving community-led MSK or physiotherapy care may therefore be missed, limiting representativeness.

Overall, community-led MSK and physiotherapy treatment was associated with more favourable earnings, employment and benefit receipt trajectories than expected from pre-treatment trends. The findings support further investigation of the wider economic and employment-related outcomes of community-led services. This research could inform future cost-effectiveness analysis of extending access to community-led services.

## Author contributions

D.A. and V.N. designed the study. H.A. and C.N. performed the data analysis. All authors contributed to interpretation of the study results. C.N. wrote the first draft of the manuscript. All authors reviewed and revised the manuscript and approved the final version.

## Data availability

The linked data sources used in this study are not publicly available and are subject to controlled access due to their sensitive nature. Researchers can apply to access Hospital Episode Statistics and the Community Services Data Set data via NHS England’s Data Access Request Service (DARS): https://digital.nhs.uk/services/data-access-request-service-dars.

## Ethics

Ethical approval was obtained from the National Statisticians Data Ethics Advisory Committee (NSDEC23(18)).

## Patient and public involvement

Patients and members of the public were not directly involved in the design, conduct, analysis, interpretation or reporting of this study, which used existing, de-identified administrative data.

## Key points

- By linking NHS community services records with the 2011 Census, death registrations, and administrative data on payroll and welfare payments, the study is among the first to examine earnings, employment and benefit receipt together following community-led MSK and physiotherapy treatment.
- In the 12 months leading up to community-led MSK treatment, employment and earnings declined while benefit receipt increased, suggesting individuals may access welfare and social security services when their condition is already affecting their ability to work.
- Following treatment, earnings and employment were higher, and benefit receipt was lower than expected from pre-treatment trends. This suggests community-led MSK treatment may help increase labour market participation.
- At 60 months after treatment, Physiotherapy Services were associated with monthly earnings that were £668 higher, likelihood of employment that was
- 8.2 percentage points higher and prevalence of benefit receipt that was 7.4 percentage points lower than expected from the pre-treatment trajectory. MSK Services were associated with monthly earnings that were £465 higher, likelihood of employment that was 4.4 percentage points higher and prevalence of benefit receipt that was 17.1 percentage points lower than expected from the pre-treatment trajectory.
- Therefore, community-led MSK and physiotherapy treatment may be beneficial for wider economic outcomes, including increased labour market participation and lower benefit receipt. However, the observational design means the results should be interpreted as associations rather than evidence that treatment necessarily caused the improvements.

