## Supplementary Materials for "Associations between community-led musculoskeletal treatment and earnings, employment and benefit receipt: a national linked data study in England"

**Supplementary Table 1: Data sources, coverage and use in the study**

| **Data source** | **Provider** | **Coverage used in study** | **Purpose in the study** |
| --- | --- | --- | --- |
| **Community Services Data Set (CSDS)** | NHS England | 1 April 2017 to 30 November 2022 | Identified the study cohorts: adults receiving community-led treatment for an MSK condition through Physiotherapy Services or broader MSK Services. Used referral and appointment information to define treatment and treatment timing. The end date reflects the latest CSDS records available for the analysis. |
| **2011 Census** | Office for National Statistics | 2011 | Provided the sociodemographic characteristics for both cohorts. Inclusion required individuals to have been enumerated in the 2011 Census as usual residents of England i.e., anyone who was in the UK and had stayed, or intended to stay, in the UK for a period of 12 months or more or had a permanent UK address, was temporarily outside the UK, and intended to be outside the UK for less than 12 months. |
| **Pay As You Earn Real Time Information** | HM Revenue and Customs | 1 April 2016 to 31 March 2025 | Used to derive gross monthly employee earnings and paid employee status. Records were converted to monthly observations. Earnings were top-coded at the 99.9th percentile and deflated to 2025 prices using CPIH. PAYE covers employees and does not capture self-employment. |
| **Benefits data** | Department for Work and Pensions | 1 April 2016 to 31 March 2025 | Used to identify monthly receipt of any qualifying benefit, including disability benefits, employment support benefits, Universal Credit-related benefits and Carer's Allowance. |
| **Death registrations** | Office for National Statistics | 1 January 2009 to 31 December 2025 | Used to identify deaths and censor individuals' follow-up after death. |
| **Hospital Episode Statistics, Admitted Patient Care (HES APC)** | NHS England | Before the study period (prior to 1 April 2016) and during the study period (1 April 2016 – 31 March 2025) | Used only for the sensitivity analysis to identify and exclude individuals with an inpatient record within the Trauma and Orthopaedics specialty, reducing the potential influence of secondary-care treatment. |

**Supplementary Table 2: Benefits included in the benefits receipt outcome**

| **Benefit category** | **Benefits included** |
| --- | --- |
| Disability benefits | Disability Living Allowance; Personal Independence Payment |
| Employment support benefits | Employment and Support Allowance; Incapacity Allowance; Passported Incapacity Benefit; Severe Disablement Allowance |
| Universal Credit benefits excluding employment support benefits | Income Support; Jobseeker’s Allowance; Housing Benefit; Universal Credit |
| Universal Credit benefits including employment support benefits | Income Support; Jobseeker’s Allowance; Housing Benefit; Universal Credit; Employment and Support Allowance; Incapacity Allowance; Passported Incapacity Benefit; Severe Disablement Benefit |
| Other | Carer’s Allowance |

**Supplementary Table 3: Sociodemographic characteristics of the study population**

| **Service type** | **Characteristic** | **Group** | **N** | **Percentage (%)** |
| --- | --- | --- | --- | --- |
| Physiotherapy Services | Age in years  (Mean 46.8, SD 8.0) | 25 to 34 | 6,354 | 10.1 |
|  |  | 35 to 44 | 16,506 | 26.2 |
|  |  | 45 to 54 | 27,419 | 43.6 |
|  |  | 55 to 64 | 12,631 | 20.1 |
|  | Sex | Female | 38,857 | 61.8 |
|  |  | Male | 24,053 | 38.2 |
|  | Ethnic group | Bangladeshi | 297 | 0.5 |
|  |  | Black African | 597 | 0.9 |
|  |  | Black Caribbean | 583 | 0.9 |
|  |  | Chinese | 184 | 0.3 |
|  |  | Indian | 797 | 1.3 |
|  |  | Mixed | 795 | 1.3 |
|  |  | Other | 1,033 | 1.6 |
|  |  | Pakistani | 1,277 | 2.0 |
|  |  | White British | 54,927 | 87.3 |
|  |  | White Other | 2,420 | 3.8 |
|  | Index of Multiple Deprivation quintiles | 1 (most deprived) | 12,879 | 20.5 |
|  |  | 2 | 13,670 | 21.7 |
|  |  | 3 | 14,125 | 22.5 |
|  |  | 4 | 12,379 | 19.7 |
|  |  | 5 (least deprived) | 9,857 | 15.7 |
| Sample size: 62,910 | | | | |
| Musculoskeletal Services | Age in years  (Mean 46.7, SD 8.0) | 25 to 34 | 12,337 | 10.3 |
|  |  | 35 to 44 | 32,025 | 26.8 |
|  |  | 45 to 54 | 51,274 | 42.9 |
|  |  | 55 to 64 | 23,982 | 20.0 |
|  | Sex | Female | 73,397 | 61.4 |
|  |  | Male | 46,221 | 38.6 |
|  | Ethnic group | Bangladeshi | 1,103 | 0.9 |
|  |  | Black African | 2,184 | 1.8 |
|  |  | Black Caribbean | 1,540 | 1.3 |
|  |  | Chinese | 436 | 0.4 |
|  |  | Indian | 3,148 | 2.6 |
|  |  | Mixed | 1,853 | 1.5 |
|  |  | Other | 3,413 | 2.9 |
|  |  | Pakistani | 1,643 | 1.4 |
|  |  | White British | 97,627 | 81.6 |
|  |  | White Other | 6,671 | 5.6 |
|  | Index of Multiple Deprivation quintiles | 1 (most deprived) | 27,928 | 23.3 |
|  |  | 2 | 26,712 | 22.3 |
|  |  | 3 | 23,526 | 19.7 |
|  |  | 4 | 21,997 | 18.4 |
|  |  | 5 (least deprived) | 19,455 | 16.3 |
| Sample size: 119,618 | | | | |

**Supplementary Table 4: Sociodemographic characteristics of the study population without HES APC record during study period (used for sensitivity analysis)**

| **Service type** | **Characteristic** | **Group** | **N** | **Percentage (%)** |
| --- | --- | --- | --- | --- |
| Physiotherapy Services | Age in years  (Mean 46.4, SD 8.1) | 25 to 34 | 5,544 | 11.0 |
|  |  | 35 to 44 | 13,917 | 27.5 |
|  |  | 45 to 54 | 21,692 | 42.9 |
|  |  | 55 to 64 | 9,440 | 18.7 |
|  | Sex | Female | 31,659 | 62.7 |
|  |  | Male | 18,846 | 37.3 |
|  | Ethnic group | Bangladeshi | 275 | 0.5 |
|  |  | Black African | 530 | 1.0 |
|  |  | Black Caribbean | 505 | 1.0 |
|  |  | Chinese | 163 | 0.3 |
|  |  | Indian | 688 | 1.4 |
|  |  | Mixed | 670 | 1.3 |
|  |  | Other | 913 | 1.8 |
|  |  | Pakistani | 1,119 | 2.2 |
|  |  | White British | 43,577 | 86.3 |
|  |  | White Other | 2,065 | 4.1 |
|  | Index of Multiple Deprivation quintiles | 1 (most deprived) | 10,496 | 20.7 |
|  |  | 2 | 10,918 | 21.6 |
|  |  | 3 | 11,304 | 22.3 |
|  |  | 4 | 9,933 | 19.6 |
|  |  | 5 (least deprived) | 7,942 | 15.7 |
| Sample size: 50,505 | | | | |
| Musculoskeletal Services | Age in years  (Mean 46.3, SD 8.1) | 25 to 34 | 10,623 | 11.1 |
|  |  | 35 to 44 | 26,742 | 27.9 |
|  |  | 45 to 54 | 40,469 | 42.2 |
|  |  | 55 to 64 | 17,957 | 18.7 |
|  | Sex | Female | 59,762 | 62.5 |
|  |  | Male | 35,873 | 37.5 |
|  | Ethnic group | Bangladeshi | 997 | 1.0 |
|  |  | Black African | 1,987 | 2.1 |
|  |  | Black Caribbean | 1,322 | 1.4 |
|  |  | Chinese | 388 | 0.4 |
|  |  | Indian | 2,791 | 2.9 |
|  |  | Mixed | 1,548 | 1.6 |
|  |  | Other | 3,014 | 3.2 |
|  |  | Pakistani | 1,458 | 1.5 |
|  |  | White British | 76,430 | 79.9 |
|  |  | White Other | 5,700 | 6.0 |
|  | Index of Multiple Deprivation quintiles | 1 (most deprived) | 22,785 | 23.8 |
|  |  | 2 | 21,510 | 22.5 |
|  |  | 3 | 18,760 | 19.6 |
|  |  | 4 | 17,319 | 18.1 |
|  |  | 5 (least deprived) | 15,417 | 16.1 |
| Sample size: 95,635 | | | | |

**Supplementary Table 5. Sociodemographic characteristics of the study population without HES APC record prior to study period (used for sensitivity analysis)**

| **Service type** | **Characteristic** | **Group** | **N** | **Percentage (%)** |
| --- | --- | --- | --- | --- |
| Physiotherapy Services | Age in years  (Mean 46.5, SD 8.0) | 25 to 34 | 5846 | 10.7 |
|  |  | 35 to 44 | 14781 | 27.1 |
|  |  | 45 to 54 | 23511 | 43.1 |
|  |  | 55 to 64 | 10434 | 19.1 |
|  | Sex | Female | 34163 | 62.7 |
|  |  | Male | 20315 | 37.3 |
|  | Ethnic group | Bangladeshi | 282 | 0.5 |
|  |  | Black African | 553 | 1.0 |
|  |  | Black Caribbean | 512 | 0.9 |
|  |  | Chinese | 176 | 0.3 |
|  |  | Indian | 723 | 1.3 |
|  |  | Mixed | 708 | 1.3 |
|  |  | Other | 944 | 1.7 |
|  |  | Pakistani | 1183 | 2.2 |
|  |  | White British | 47201 | 86.6 |
|  |  | White Other | 2196 | 4.0 |
|  | Index of Multiple Deprivation quintiles | 1 (most deprived) | 11314 | 20.7 |
|  |  | 2 | 11827 | 21.7 |
|  |  | 3 | 12179 | 22.3 |
|  |  | 4 | 10643 | 19.5 |
|  |  | 5 (least deprived) | 8609 | 15.8 |
| Sample size: 54,478 | | | | |
| Musculoskeletal Services | Age in years  (Mean 46.4, SD 8.1) | 25 to 34 | 11365 | 10.9 |
|  |  | 35 to 44 | 28832 | 27.6 |
|  |  | 45 to 54 | 44184 | 42.3 |
|  |  | 55 to 64 | 19971 | 19.1 |
|  | Sex | Female | 64903 | 62.3 |
|  |  | Male | 39272 | 37.7 |
|  | Ethnic group | Bangladeshi | 1035 | 1.0 |
|  |  | Black African | 2018 | 1.9 |
|  |  | Black Caribbean | 1379 | 1.3 |
|  |  | Chinese | 422 | 0.4 |
|  |  | Indian | 2927 | 2.8 |
|  |  | Mixed | 1642 | 1.6 |
|  |  | Other | 3149 | 3.0 |
|  |  | Pakistani | 1533 | 1.5 |
|  |  | White British | 83968 | 80.6 |
|  |  | White Other | 6102 | 5.9 |
|  | Index of Multiple Deprivation quintiles | 1 (most deprived) | 24359 | 23.3 |
|  |  | 2 | 23328 | 22.4 |
|  |  | 3 | 20588 | 19.7 |
|  |  | 4 | 19091 | 18.3 |
|  |  | 5 (least deprived) | 16986 | 16.3 |
| Sample size: 104,175 | | | | |

**Supplementary Figure 1: Study population flow diagram**

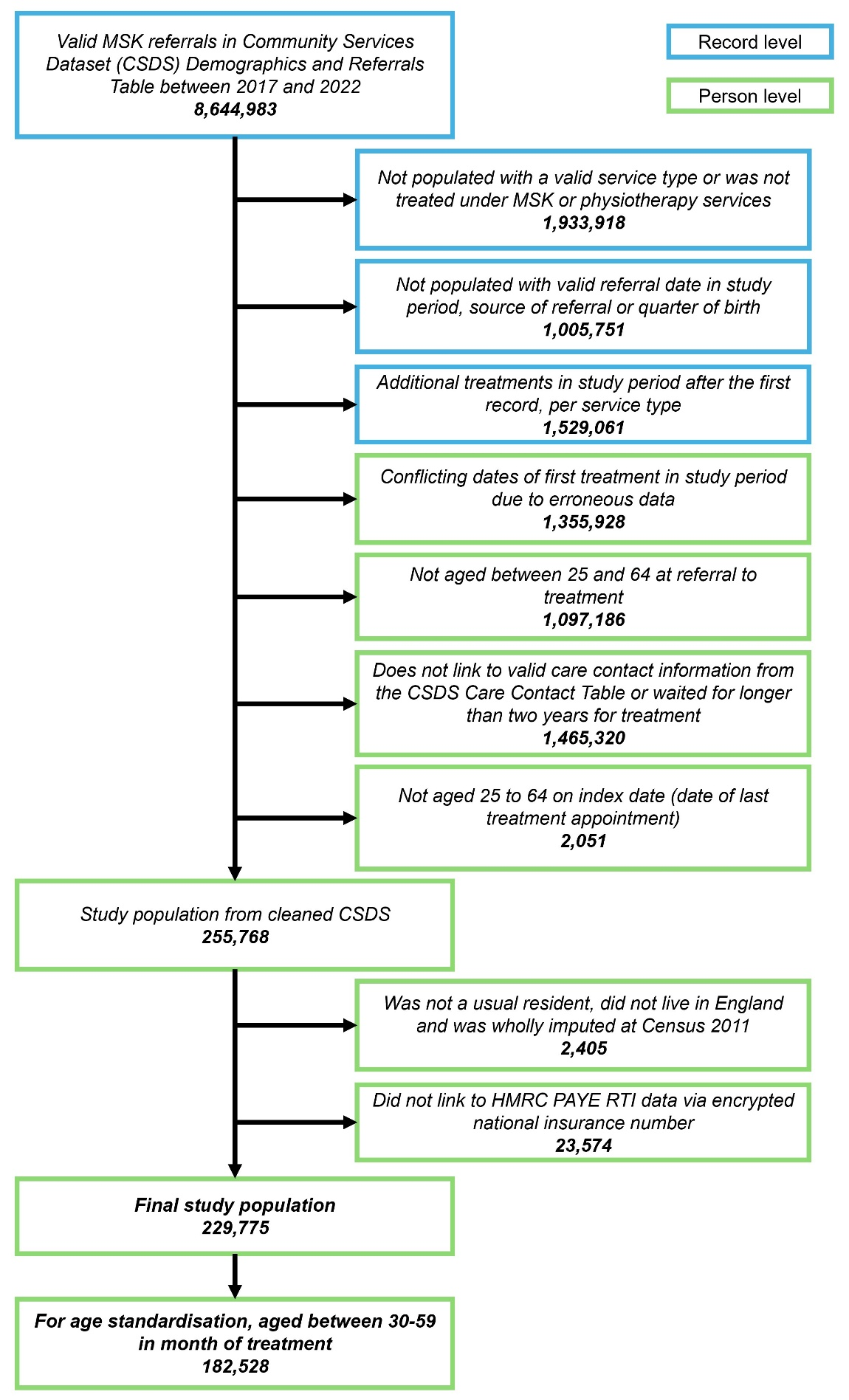

**Supplementary Figure 2: Age-standardised trajectories of labour market outcomes with second-order polynomial counterfactual model**

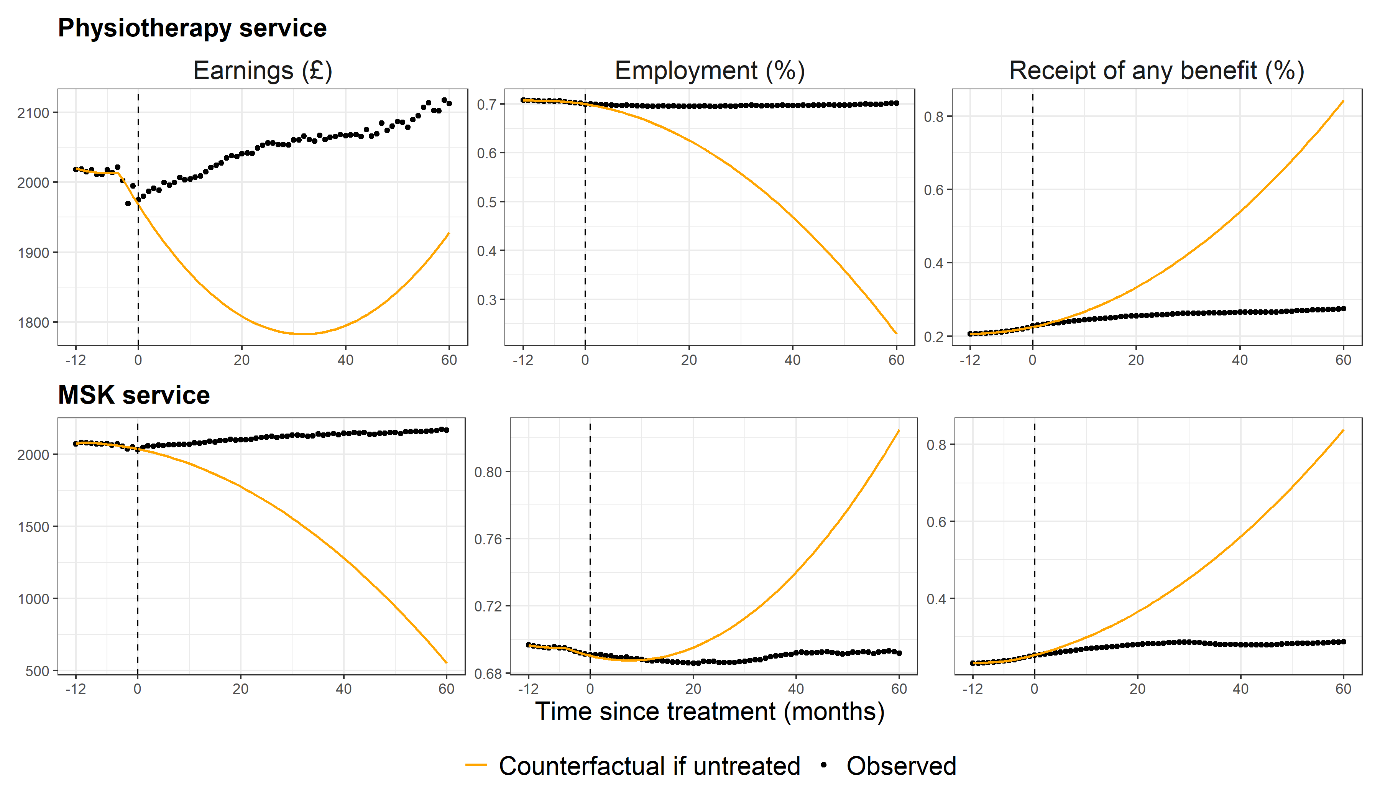

**Supplementary Figure 3: Age-standardised trajectories of labour market outcomes with third-order polynomial counterfactual model**

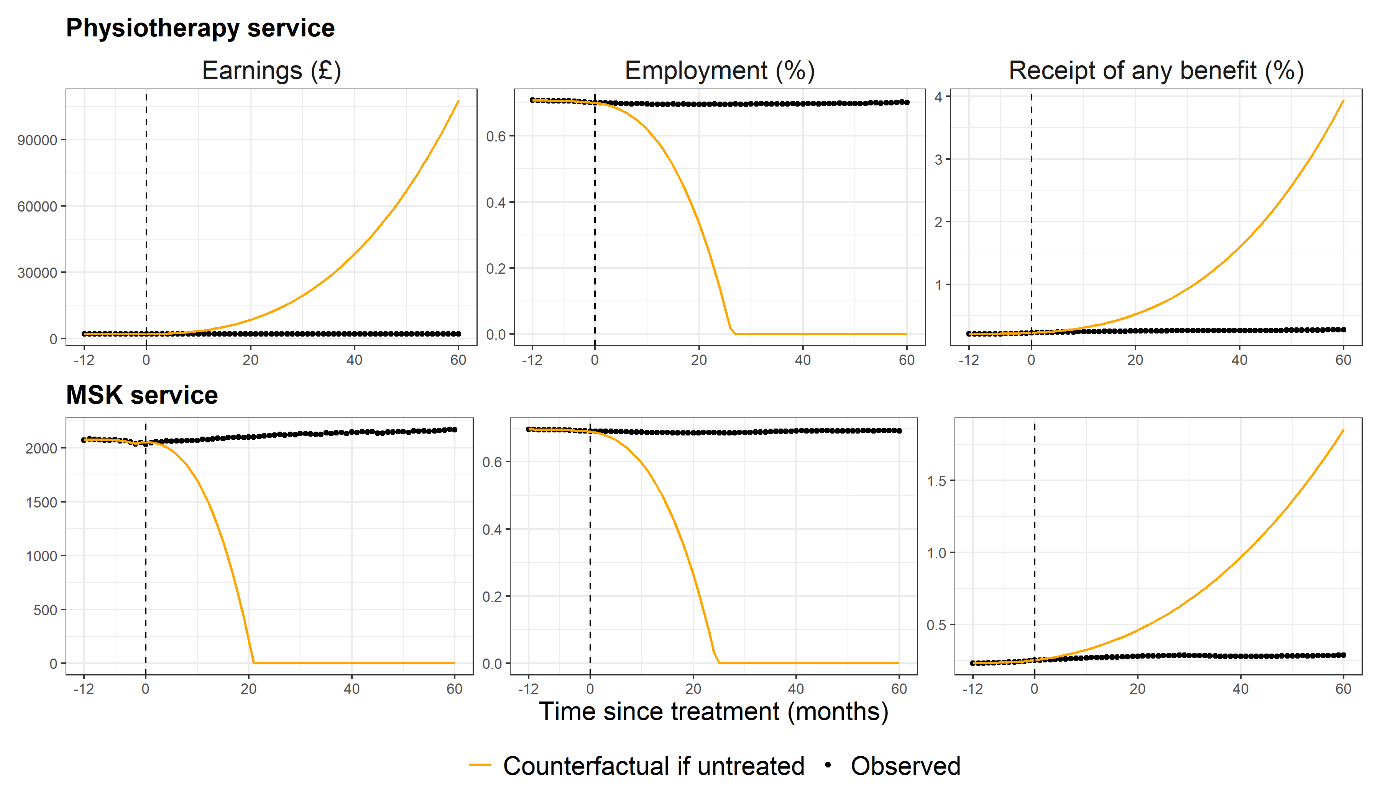

**Supplementary Figure 4. Age-standardised trajectories of earnings amongst the employed**

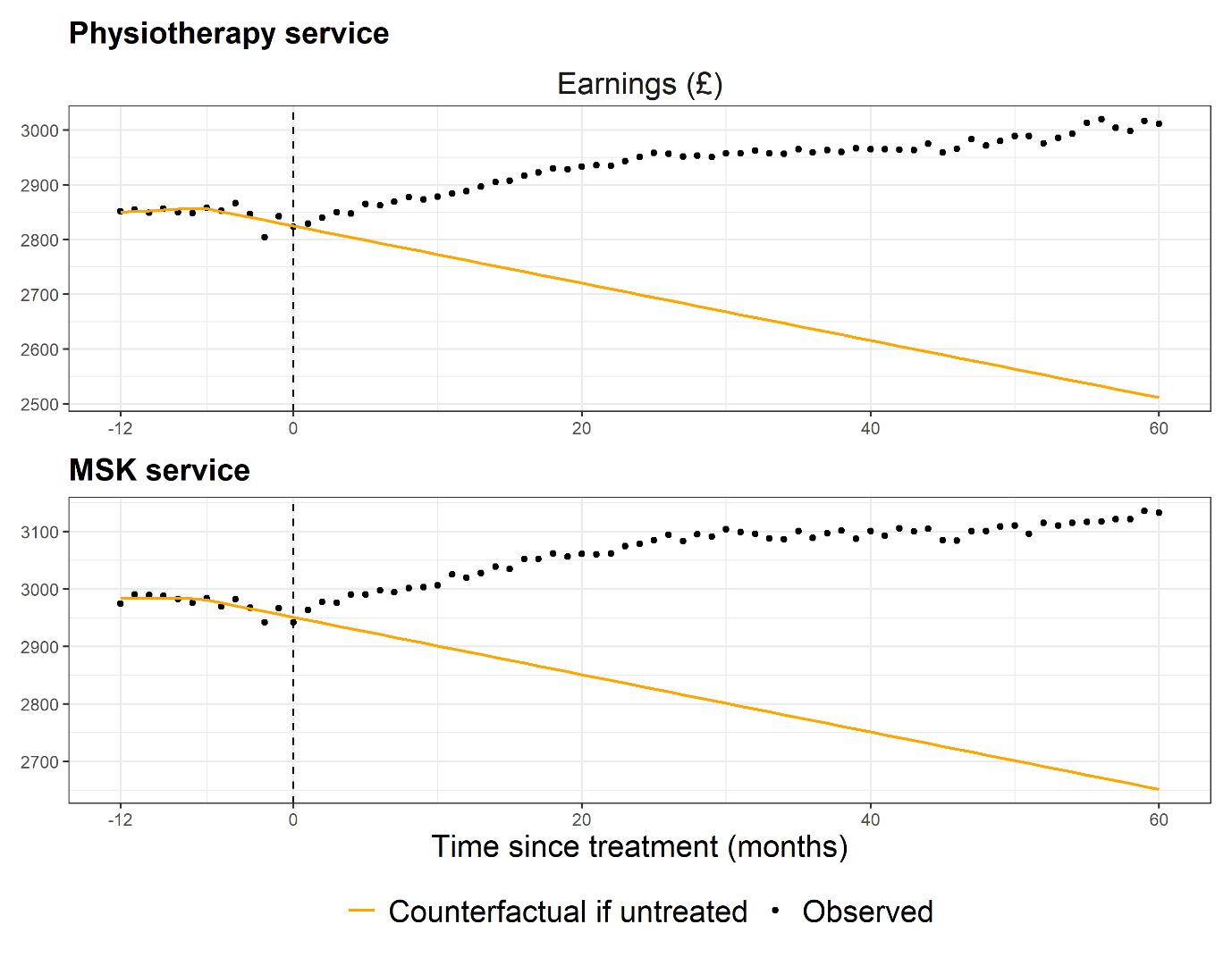

**Supplementary Figure 5: Treatment effects of cohorts without secondary care record prior to treatment with community-led Physiotherapy Services**

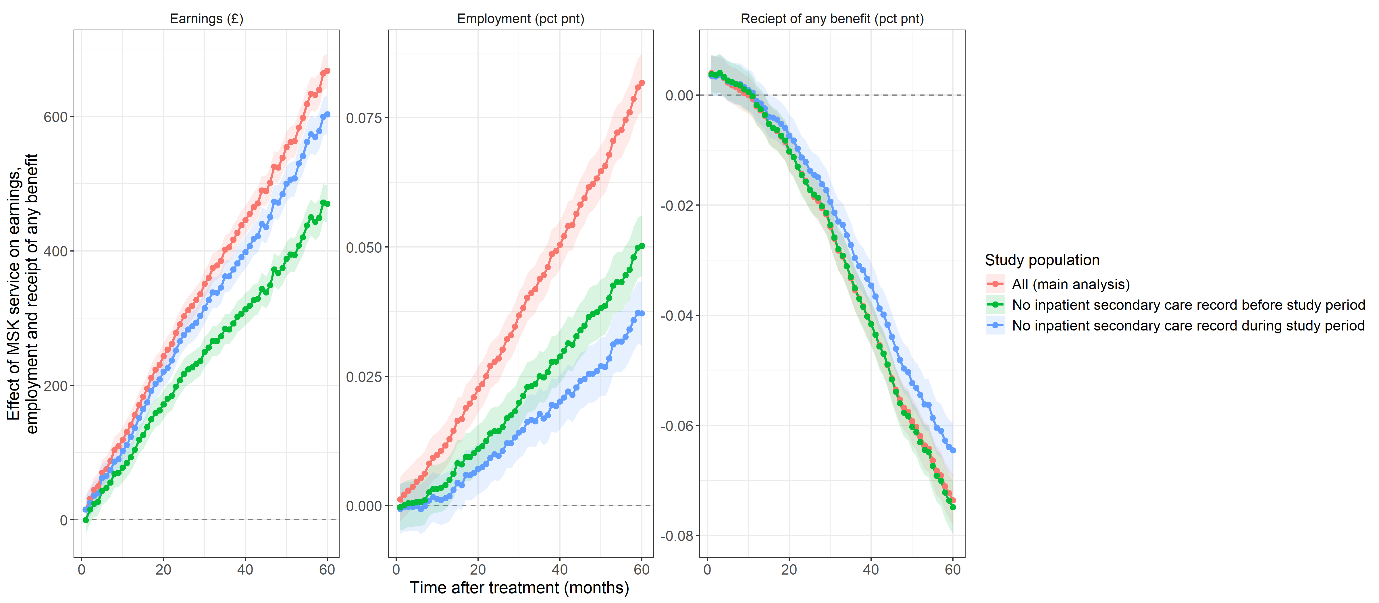

**Supplementary Figure 6: Treatment effects of cohorts without secondary care record prior to treatment with community-led MSK Services**

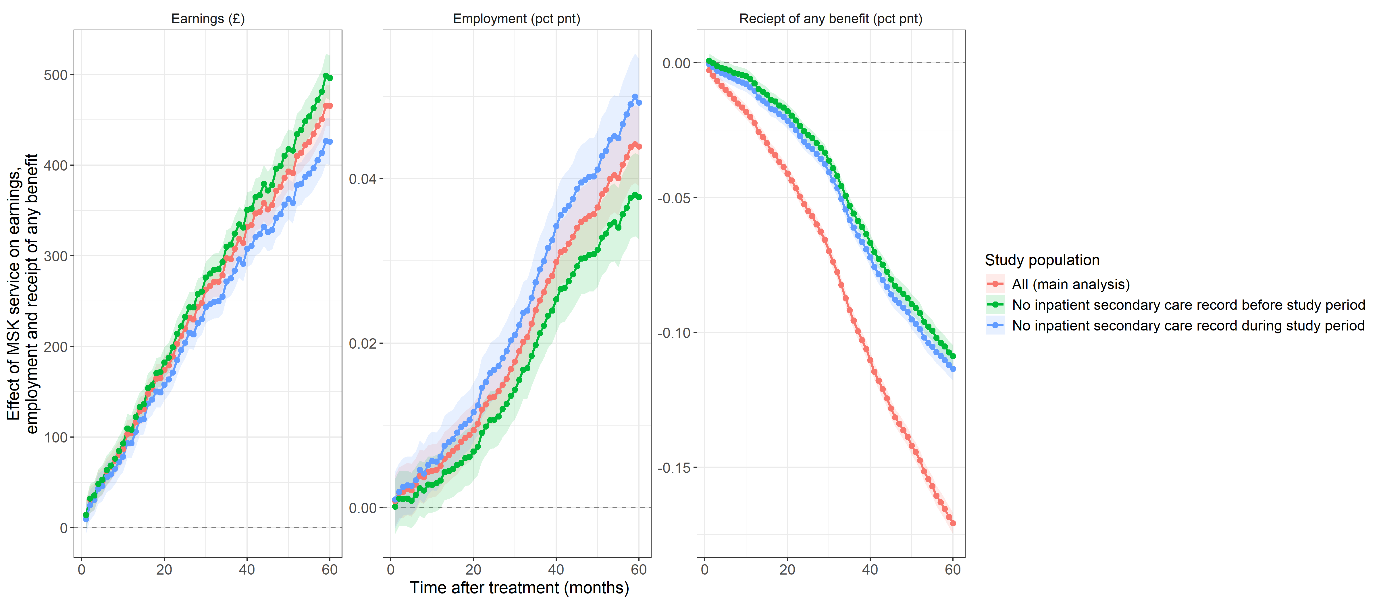

**Supplementary Figure 7. Treatment effects stratified by sex for Physiotherapy Services**

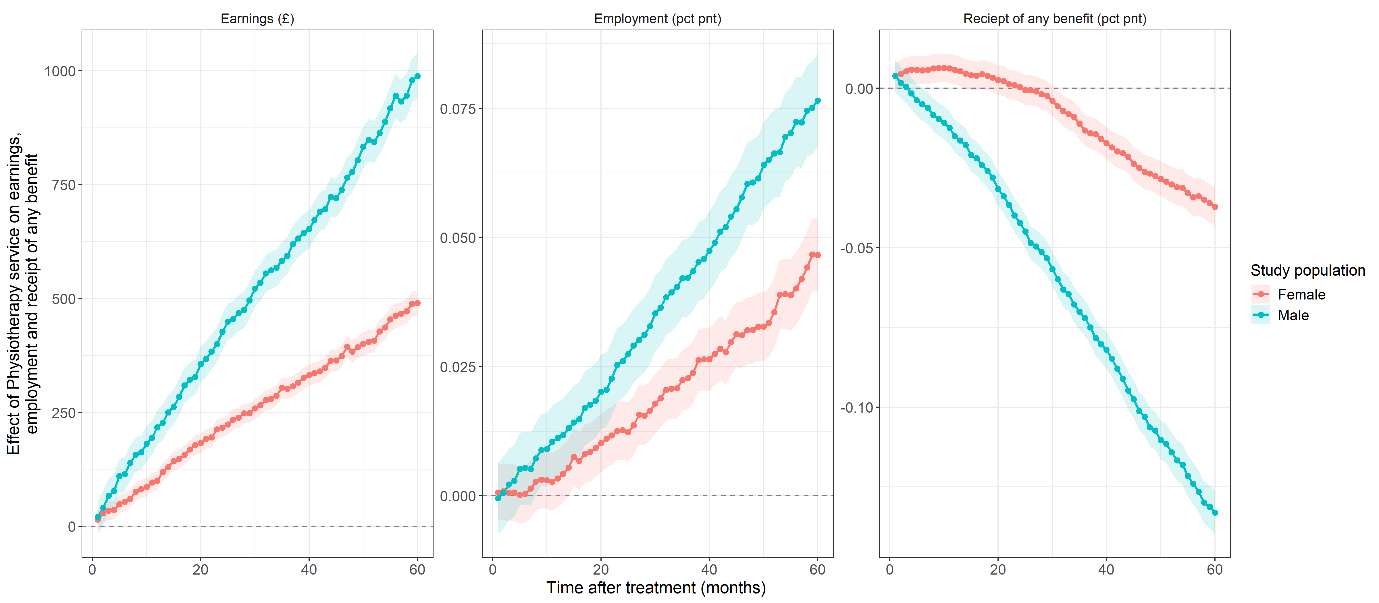

**Supplementary Figure 8. Treatment effects stratified by sex for MSK Services**

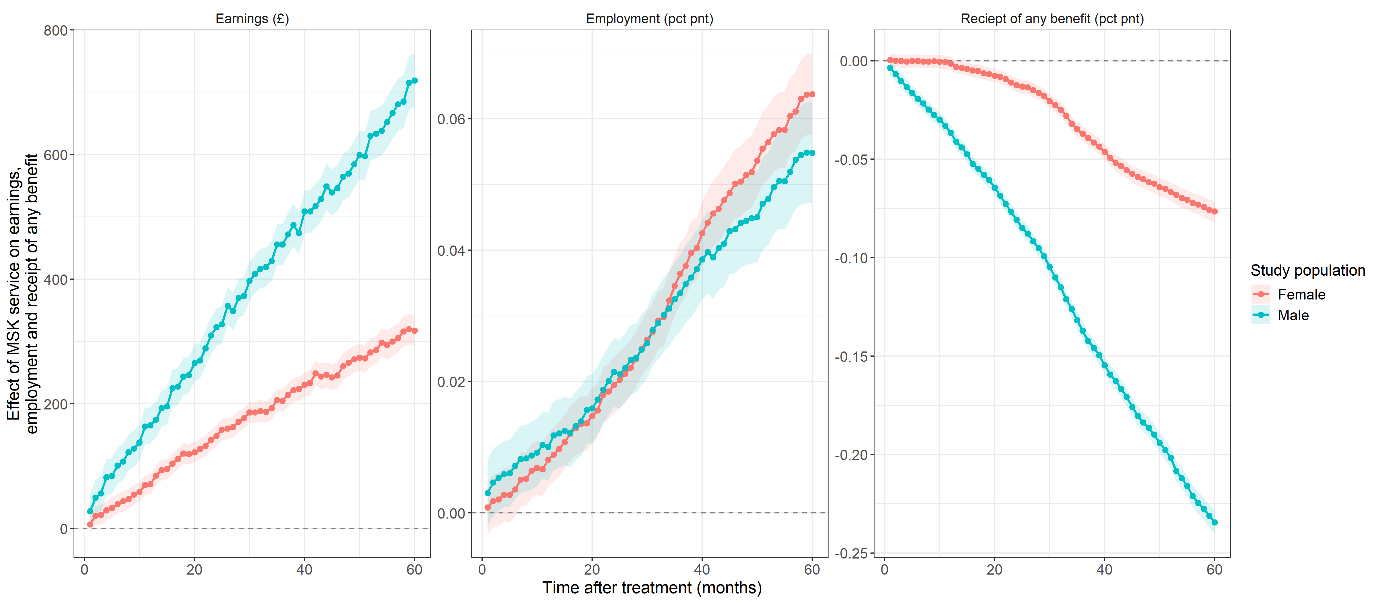
